# Multi-day rhythms coordinate seizure risk across the thalamocortical network

**DOI:** 10.64898/2026.12.20.26370714

**Authors:** Nandini P. Sekar, Adam C. Glaser, Max Liu, Muhammad Furqan Afzal, Lise Johnson, Martha J. Morrell, John D. Rolston, Edward F. Chang, Maxime O. Baud, Ankit N. Khambhati, Vikram R. Rao

## Abstract

Seizures in epilepsy canonically occur at random, but recent studies involving focal epilepsy have revealed that cycles of epileptiform brain activity organize seizure timing. However, whether these cycles are local properties of seizure foci or distributed, network-level phenomena is unknown. To address this, we leveraged a unique dataset of chronic, intracranial, bilateral thalamocortical recordings from an implanted neurostimulation device in ten individuals with Lennox-Gastaut syndrome, a secondary network epilepsy. Circadian and multidien (multi-day) cycles synchronized epileptic discharges across cortex and thalamus in both hemispheres, and synchrony was reduced in the setting of interhemispheric disconnection by corpus callosotomy. Seizures occurred preferentially on rising phases of multidien cycles, and thalamic cycles reliably forecasted days with highest seizure frequency in a subset of individuals. The relative strength of circadian and multidien cycles predicted seizure reduction with neurostimulation. Thus, seizure cycles are coordinated across bilateral thalamocortical networks and represent clinically relevant disease biomarkers.

## Main

Cyclical patterns of seizures in epilepsy have been recognized for millennia^1–5^. Yet seizure unpredictability ranks among the most disabling aspects of epilepsy^6^, creating looming uncertainty and demanding constant vigilance^1,3,4,7^. Growing evidence in focal epilepsy suggests that seizure likelihood is organized by circadian (∼24h) and multidien (multi-day; days to weeks) fluctuations in epileptic discharges, known as interictal epileptiform activity (IEA). Seizures occur preferentially at specific phases of these IEA cycles, raising the prospect of forecasting seizures that begin in a focal area of the brain^8–18^.

However, it is unknown whether such cycles exist in generalized or “network” epilepsies, including those involving drop attacks, which carry a high risk of injury and an urgent need for control. The mechanisms that generate IEA cycles remain unknown^11,13,19,20^, and it is unclear whether cycles reflect local dynamics of seizure-generating tissue or a property of large-scale brain networks. This challenge is particularly acute in Lennox-Gastaut syndrome (LGS), a severe childhood-onset developmental and epileptic encephalopathy characterized by drug-resistant seizures, including disabling drop attacks, for which treatment options are limited^21–23^. Diverse etiologies, from structural brain lesions to genetic variants, converge on a common final pathway of synchronized activity in bilateral thalamocortical networks^23–27^, making LGS a model network epilepsy and a natural setting in which to study how brain-wide rhythms organize seizure timing.

The thalamus is a broadly connected network hub that plays a central role in seizures of diffuse or multifocal origin. Neuromodulation therapies that target the thalamus have emerged for focal^28,29^ and generalized^30,31^ epilepsies. Yet evidence of whether IEA cycles are detectable from the thalamus is limited^32,33^, cycles recorded simultaneously from thalamus and cortex in both hemispheres have not been described, and the relationship between thalamic and cortical cycles of IEA is unknown.

Here, we investigate how seizure cycles are organized across thalamocortical networks in people living with LGS. In an ongoing clinical trial (NCT05339126), people with LGS were implanted with responsive neurostimulation devices recording simultaneously from bilateral thalami and frontal cortices for months^27,34^. We used these recordings to ask several questions. First, are IEA cycles expressed in the thalamus, and are they coordinated across the thalamocortical network? Second, do these network cycles organize seizure timing, and can thalamic cycles forecast days of unusually high seizure burden? Third, do cycles relate to the effects of therapeutic neurostimulation, both as a predictor of who responds and as a target that stimulation modifies? Together, these questions test whether seizure cycles in LGS emerge as a network property that can be tracked, and ultimately treated, from the thalamus.

## Results

To characterize the thalamocortical dynamics underlying cycles of generalized seizures and to identify a network biomarker of generalized seizures, we studied participants with LGS enrolled in the ongoing clinical trial of responsive neurostimulation (RNS^®^ System; NeuroPace, Inc.). Of the 20 trial participants, 10 had data usable for this analysis (6 male, Extended Data Table 1). Each participant was implanted with two RNS Neurostimulators, one in each hemisphere, each with one strip lead on the frontal cortex and one depth lead in the ipsilateral centromedian nucleus of the thalamus (Fig.1a), sampling intracranial electroencephalography (iEEG) from a total of four sites (left and right cortex, left and right thalamus). The device stored hourly counts of interictal epileptiform activity (IEA), defined here, in accordance with prior work^35^, as hourly rates of epileptiform discharges detected by participant-specific algorithms configured by clinicians. Recorded signals were sensed by two detectors, one sensitive to low frequency and one to high frequency activity, and IEA was their combined count unless stated otherwise. We conducted all analyses on IEA counts obtained from the sham period, when the participants were not receiving therapeutic stimulation, which varied in duration across participants with a median of 91 d (IQR 87–97 d, Figs. 1-4).

**Extended Data Table 1:**
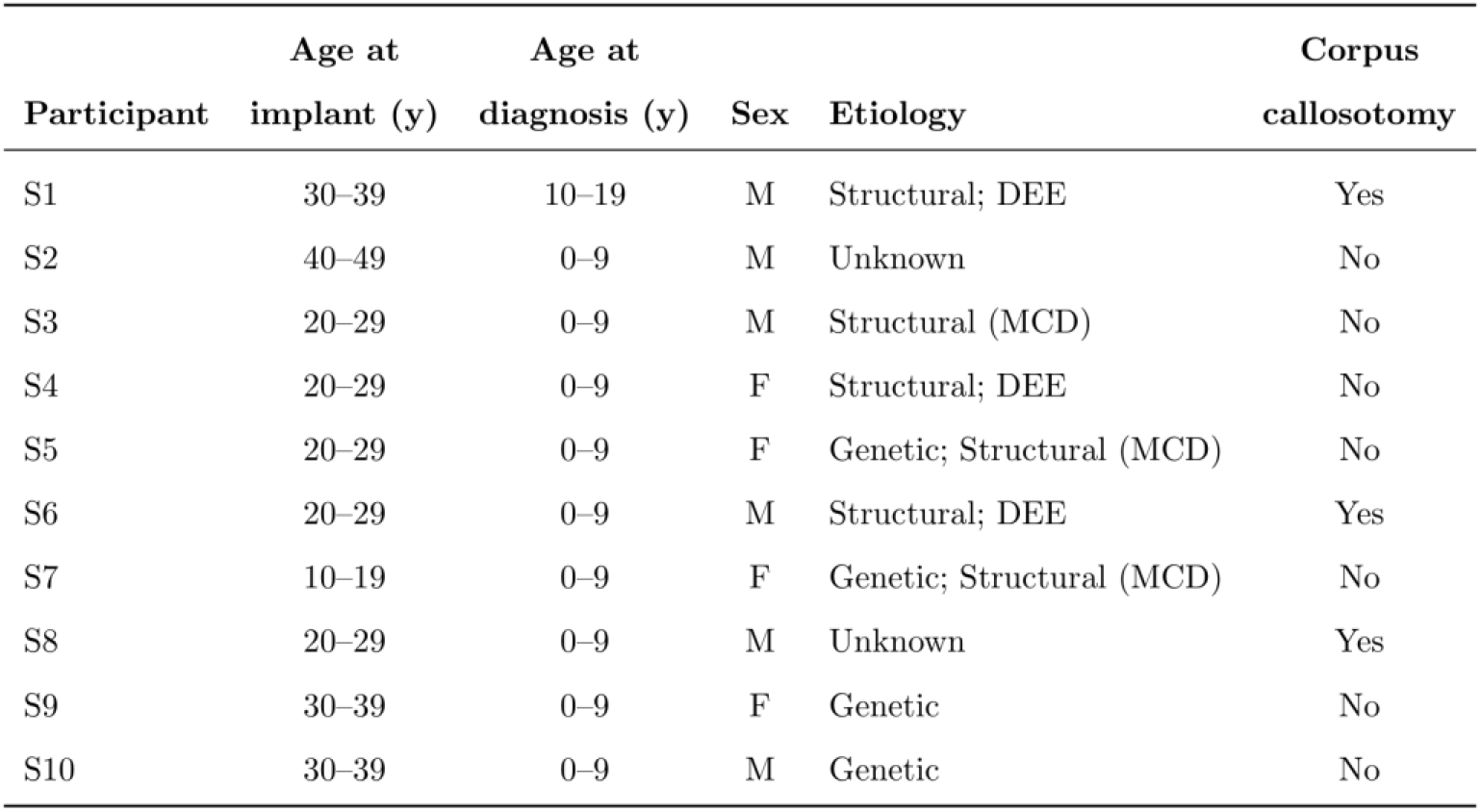
Demographic and clinical characteristics of the participants. DEE, developmental and epileptic encephalopathy; F, female; M, male; MCD, malformation of cortical development.

| **Participant** | **Age at implant (y)** | **Age at diagnosis (y)** | **Sex** | **Etiology** | **Corpus callosotomy** |
|---|---|---|---|---|---|
| S1 | 30–39 | 10–19 | M | Structural; DEE | Yes |
| S2 | 40–49 | 0–9 | M | Unknown | No |
| S3 | 20–29 | 0–9 | M | Structural (MCD) | No |
| S4 | 20–29 | 0–9 | F | Structural; DEE | No |
| S5 | 20–29 | 0–9 | F | Genetic; Structural (MCD) | No |
| S6 | 20–29 | 0–9 | M | Structural; DEE | Yes |
| S7 | 10–19 | 0–9 | F | Genetic; Structural (MCD) | No |
| S8 | 20–29 | 0–9 | M | Unknown | Yes |
| S9 | 30–39 | 0–9 | F | Genetic | No |
| S10 | 30–39 | 0–9 | M | Genetic | No |

**Figure 1:**
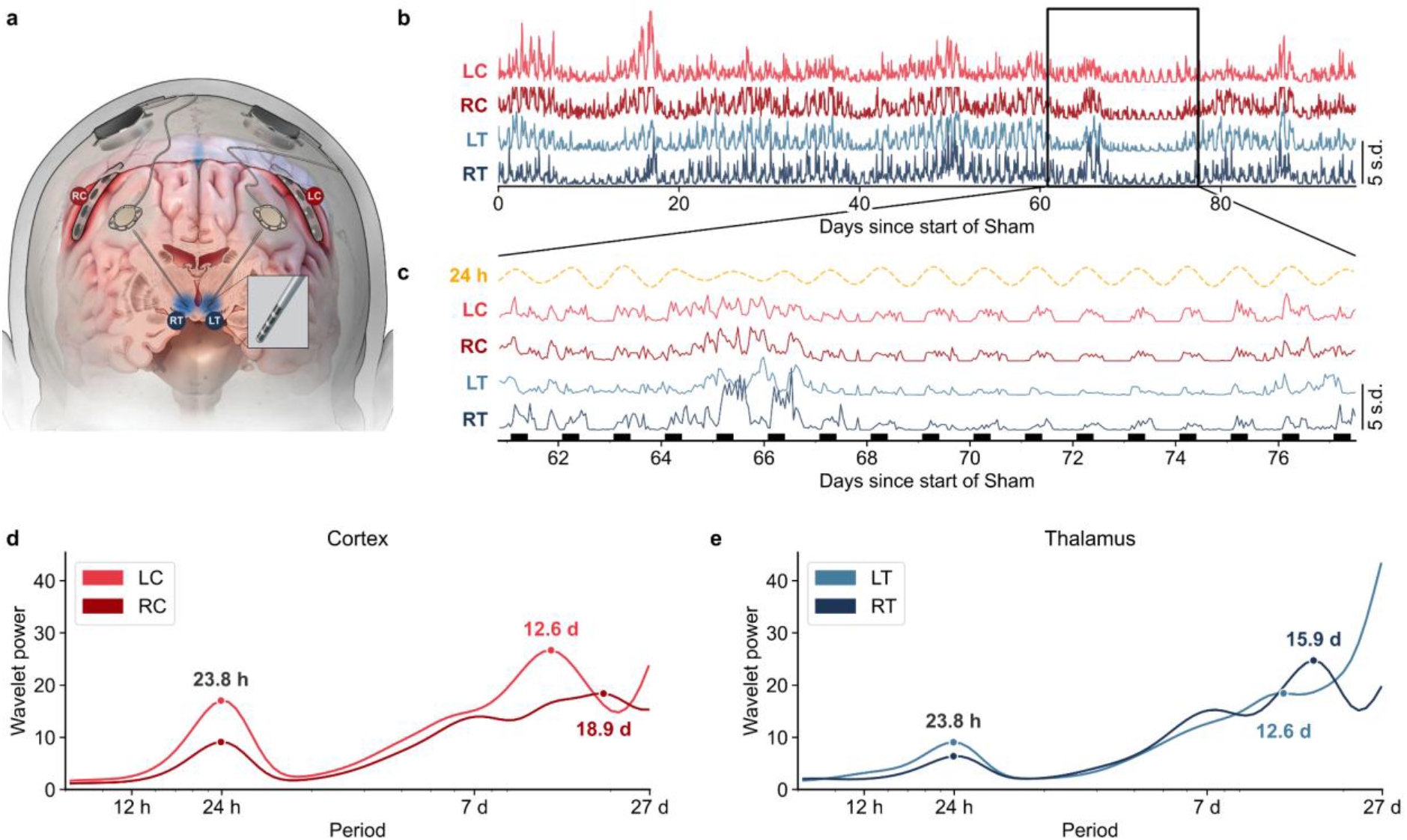
**Circadian and multidien IEA cycles in thalamus and cortex**. **a.** Schematic showing two cranially implanted neurostimulators (RNS System), each connected to one thalamic depth lead (centromedian nucleus) and one frontal cortical strip lead, providing bi-hemispheric chronic intracranial EEG of thalamocortical networks. Panels b–e show data from a single representative participant. **b.** Hourly IEA counts (z-scored) from four EEG channels — left cortex (LC), right cortex (RC), left thalamus (LT), and right thalamus (RT) (scale bar, 5 s.d.) — showing synchronous multidien rhythmicity in thalamocortical networks in both hemispheres. **c.** Inset of the boxed region in b, with the circadian component (24-hour wavelet reconstruction, dashed orange, top row). Black bars along the x-axis indicate nighttime (22:00–06:00). **d-e**. Wavelet power spectra of cortical (d) and thalamic (e) IEA for left and right hemispheres, showing prominent circadian (∼24 h) and multidien (∼7– 27 d) peaks.

### Circadian and multidien IEA cycles in thalamus and cortex

We first investigated a distributed network basis for seizure risk by evaluating whether fluctuations in IEA are shared across cortex and thalamus. We hypothesized that if IEA cycles are a network property, then the centromedian thalamus, which is recruited during the generalized discharges of LGS^36^, should show the same circadian and multidien cycles as cortex. We observed that IEA exhibited prominent multidien (Fig. 1b) and circadian (Fig. 1c) fluctuations in both cortex and thalamus. Time-frequency decomposition of the IEA^35^ confirmed circadian cycles and multidien cycles at participant-specific periods spanning 3–27 days in cortex and thalamus bilaterally, as shown for a representative participant (Fig. 1d,e) and across participants (Extended Data Fig. 1). The widespread spatial expression of these cycles suggests that IEA fluctuations may be synchronized across thalamocortical networks and indicates that the multidien rhythms described previously in cortical recordings also exist in subcortical networks.^35^

**Extended Data Figure 1:**
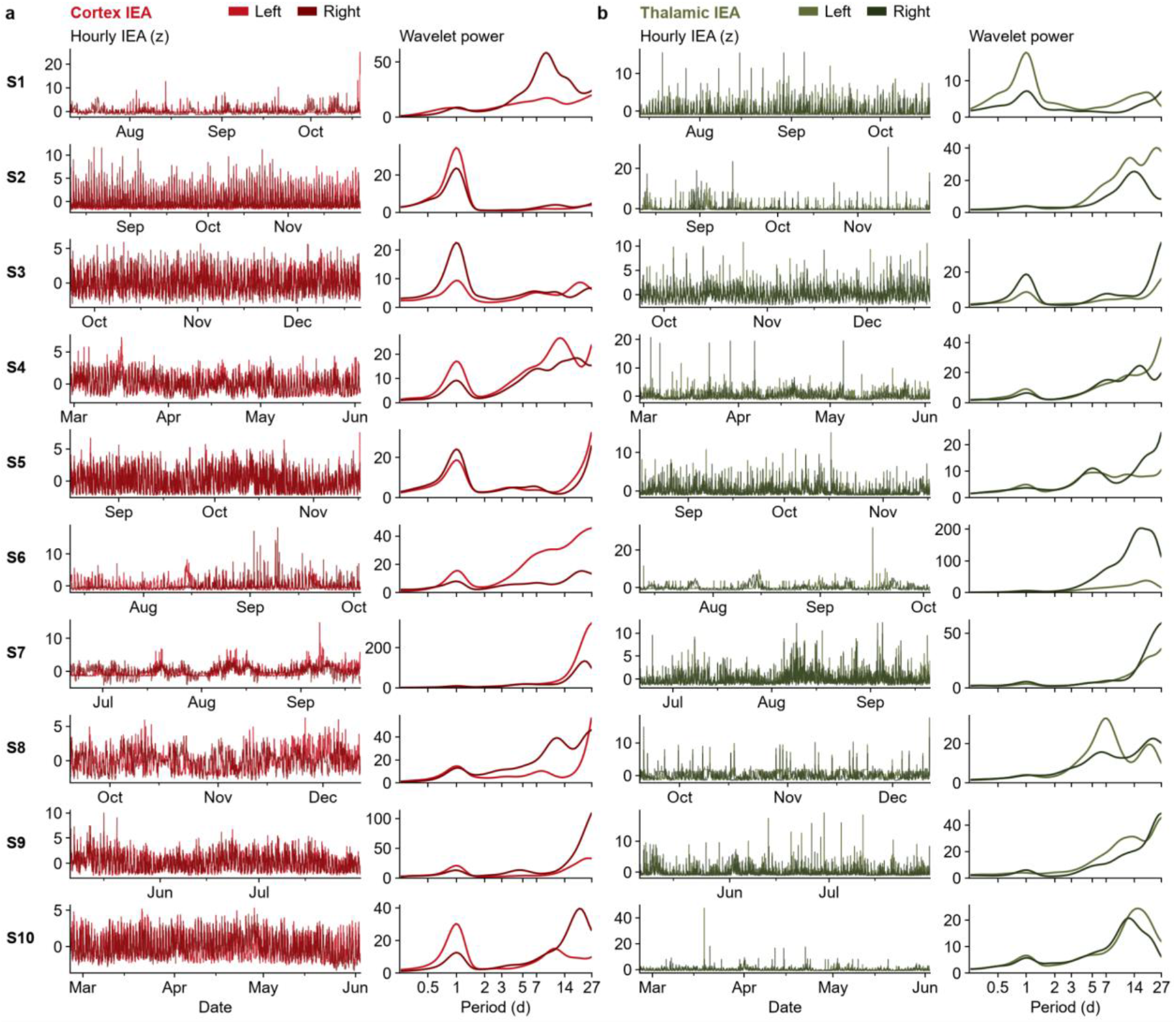
Per-participant interictal epileptiform activity (IEA) time series and wavelet power spectra. **a**. Hourly cortical IEA for the left (light red) and right (dark red) hemispheres during the sham period, with the corresponding time-averaged wavelet power spectra. **b**. Hourly thalamic IEA for the left (olive) and right (dark green) hemispheres, with the corresponding spectra. IEA is the sum of the z-scored detector counts of each lead. Most participants show a circadian (∼1 day) peak, and multidien peaks occur at participant-specific periods of ∼3–27 days. S1–S10, participants; n = 10 participants, sham period.

### Network synchrony of thalamocortical IEA cycles

Having found evidence of IEA cycles in bilateral cortex and thalamus, we next investigated their synchrony. We reasoned that cycles generated independently by each region would drift in and out of alignment, whereas cycles produced by a synchronized network would show a more stable phase relationship (Fig. 2a,b).

**Figure 2:**
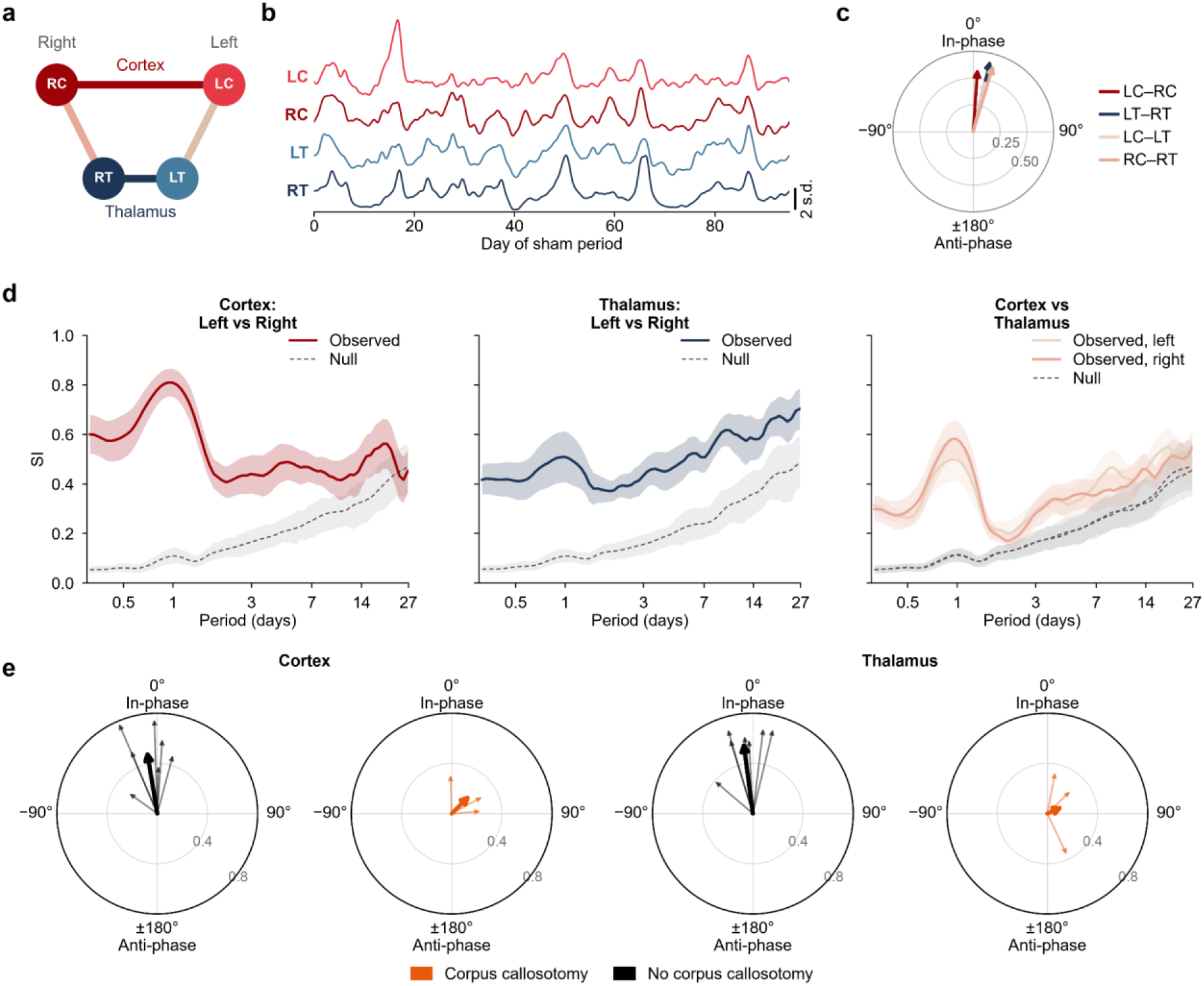
Network synchrony of thalamocortical IEA cycles. **a.** Schematic showing the recording sites and the site pairs compared in this analysis: left and right cortex (LC: light red, RC: dark red) and left and right thalamus (LT: light blue, RT: dark navy). Link colours identify each pair in panels c and d (LC–RC: red, LT–RT: blue, and ipsilateral LC–LT: light cream and RC–RT: dark cream). **b.** Multidien IEA rhythm at the four sites in one representative participant (S4) over the sham period: the real part of the band-averaged wavelet coefficient (1.5–27 days); each trace scaled to unit s.d. (scale bar: 2 s.d.). **c.** Multidien phase differences between site pairs in the same participant. Arrow angle = mean phase difference (0°, in-phase; ±180°, anti-phase); arrow length = band-averaged synchronization index (SI). **d.** SI spectra across participants (n=10) for left vs right cortex, left vs right thalamus, and ipsilateral cortex vs thalamus (left and right hemispheres shown separately). Lines and shading: cohort mean ± s.e.m. Dashed grey lines and grey shading: mean and 5th–95th percentiles of a time-permuted null (100 surrogates per participant). **e.** Interhemispheric multidien phase differences for cortex and thalamus in participants with (orange, n = 3) and without (black, n = 7) prior corpus callosotomy. Thin arrows: individual participants (angle = mean phase difference; length = band-averaged SI). Thick arrows: group mean resultant vector.

**Extended Data Figure 2:**
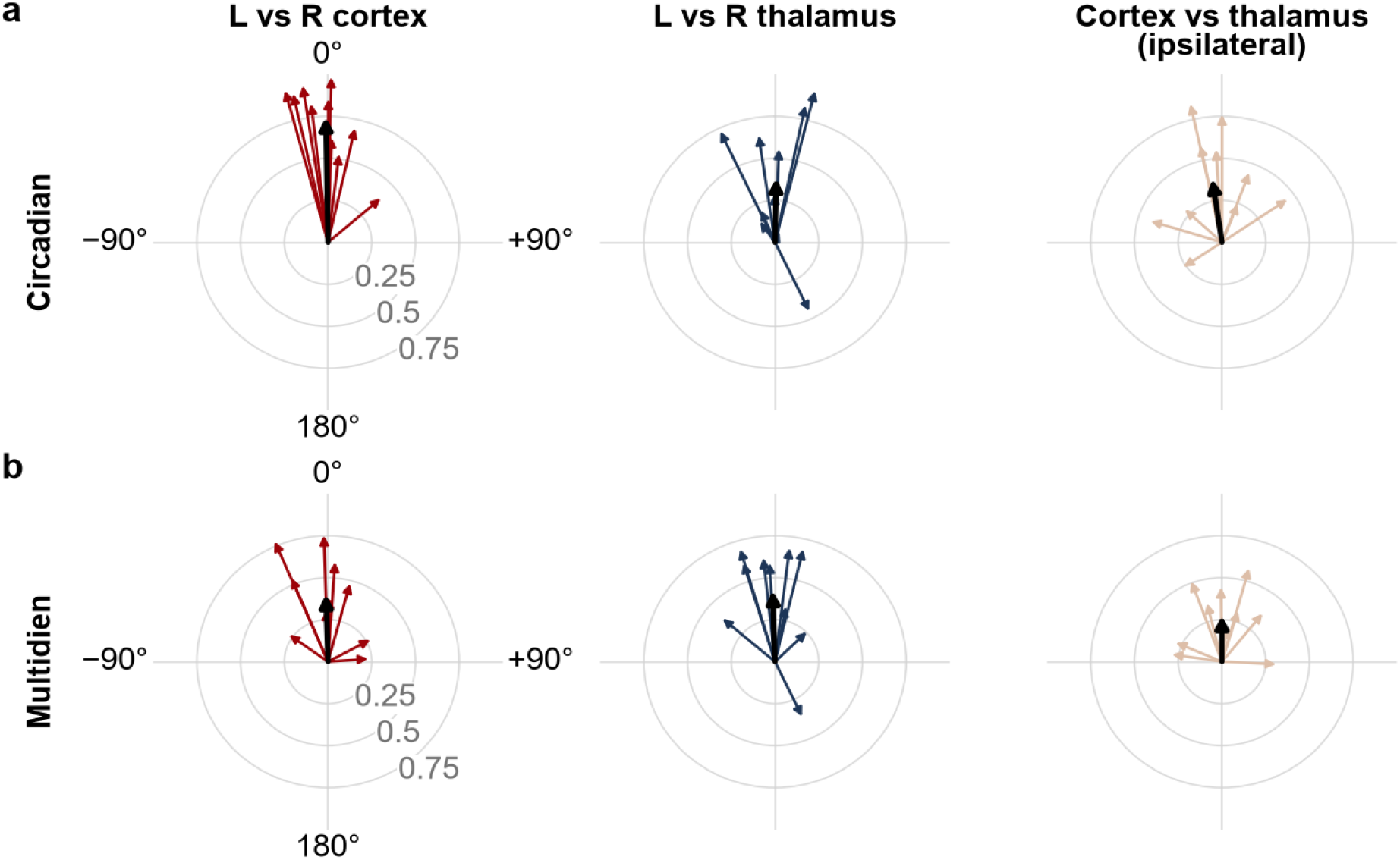
Phase relationships between recording sites. **a**. Phase differences in the circadian band (16–32 h) for left versus right cortex, left versus right thalamus, and ipsilateral cortex versus thalamus (pooled across hemispheres). Each coloured arrow is one participant (angle = mean phase difference, length = band-averaged SI), and the black arrow is the cohort mean resultant vector. All polar plots share the same radial scale and angle convention (0° = in phase). **b**. Phase differences in the multidien band (1.5–27 days). Cohort mean phase differences were within 13° of in-phase for every pair in both bands. n = 10 participants, sham period.

To resolve these possibilities, we computed the synchronization index (SI; the phase-locking value between two IEA series), which measures how consistently two cycles maintain a phase offset over time, for three pairs of regions: cortico-cortical (left vs. right cortex), thalamothalamic (left vs. right thalamus), and ipsilateral thalamocortical (cortex vs. thalamus in the same hemisphere) (Fig. 2c). IEA cycles showed significant synchrony across all three region pairs at both circadian and multidien timescales (p < 0.01, permutation test; Fig. 2d). Still, synchrony was not uniform, and which pair of regions was most tightly coupled depended on the timescale. At the circadian timescale, cortico-cortical IEA synchrony was tightest (median circadian SI 0.84 [IQR 0.64–0.93], compared with 0.50 [0.23–0.71] thalamothalamic and 0.45 [0.32–0.58] thalamocortical; cortico-cortical > thalamocortical, p = 0.014). At the multidien timescale, by contrast, thalamothalamic IEA synchrony was tightest (median multidien SI 0.60 [IQR 0.37–0.67], compared with 0.43 [0.28–0.58] cortico-cortical and 0.34 [0.29–0.42] thalamocortical; thalamothalamic > thalamocortical, p = 0.027).

We next examined the phase difference between regions, i.e., whether IEA cycles in one region peak before those in another. We observed that the cycles peaked together with cohort mean phase differences within 13° of zero for every pair at both timescales (Extended Data Fig. 2), with no region consistently leading the other. Thus, in LGS, circadian IEA synchrony is strongest between the two frontal cortices, whereas multidien IEA synchrony is strongest between the two thalami, suggesting possible differential coupling or propagation in the thalamocortical network at different timescales.

### Effects of corpus callosotomy

Proposed drivers of multidien cycles include circulating biochemical factors, like hormones^37^, and coupling mechanisms within brain networks^38^, which presumably depend on structural connectivity. For the latter possibility, we hypothesized that disruption of the corpus callosum would disrupt phase synchrony of rhythms between the hemispheres. Three of the ten participants had previously undergone corpus callosotomy for clinical indications; we compared these three with the seven participants with an intact corpus callosum. Interhemispheric multidien phase differences were weaker and more dispersed in participants with prior callosotomy compared to participants with an intact corpus callosum, in both cortex and thalamus (Fig. 2e). Across the SI spectrum, cortical interhemispheric synchrony was reduced in callosotomy participants (p = 0.008, permutation test on group labels), with a comparable trend in thalamus (p = 0.058; permutation test over all 120 group assignments; Extended Data Fig. 3), suggesting that synchrony of these cycles depends at least partly on direct interhemispheric structural connectivity.

Taken together, our findings suggest that multidien IEA rhythms reflect a coordinated property of the bilateral thalamocortical network that depends on structural connectivity.

**Extended Data Figure 3:**
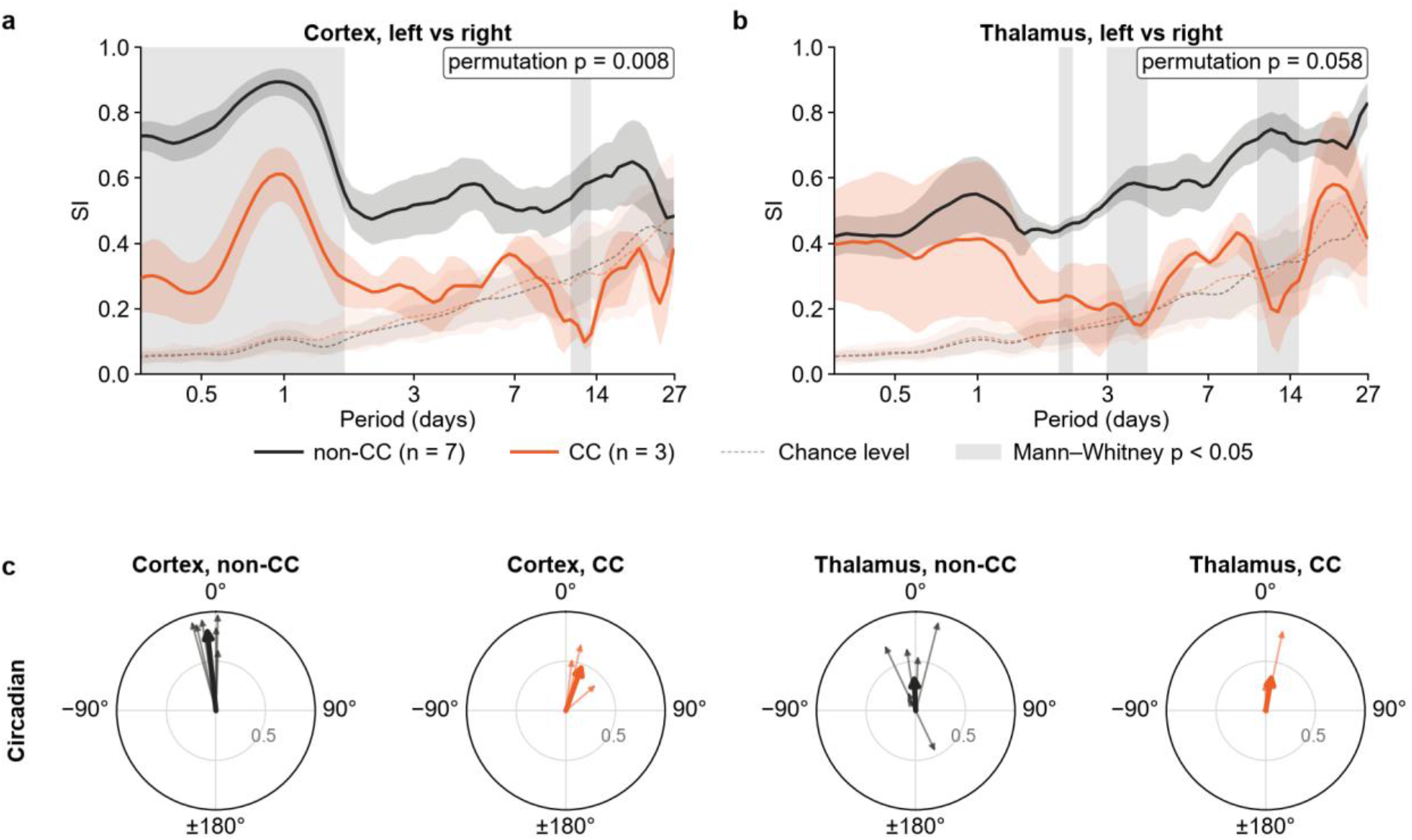
**Corpus callosotomy reduces interhemispheric synchrony. a-b**. Synchronization index (SI) between left and right cortex (a) and left and right thalamus (b) in participants with (CC, n = 3, orange) and without (non-CC, n = 7, black) corpus callosotomy. Lines show the group mean and shading ± s.e.m. Dashed lines and light bands show each group’s chance level: the mean and 5th–95th percentiles of 100 time-permuted surrogates. Grey vertical bands mark periods where the groups differ (Mann–Whitney U, p < 0.05). Inset p-values are from a permutation test over all 120 assignments of participants to groups, using the mean absolute difference between group SI spectra up to 27 days. Cortical interhemispheric synchrony was lower in CC participants (p = 0.008); thalamic synchrony showed a similar but non-significant trend (p = 0.058). **c**. Interhemispheric circadian (16–32 h) phase differences for cortex and thalamus in participants without (non-CC) and with (CC) prior callosotomy. Thin arrows: individual participants (angle = mean phase difference; length = band-averaged SI). Thick arrows: group mean resultant vector. All plots share one radial scale.

### Thalamocortical seizure cycles

Seizures in LGS are clinically and electrographically distinct from those in focal epilepsy, so the mechanisms that govern seizure timing need not be the same. We therefore tested whether IEA cycles organize the timing of seizures in LGS as they do in focal epilepsy^18,39,40^. Electrographic seizures were quantified using a proxy metric, counts of device-detected ‘long episodes’^18,39,41^ verified to have high positive predictive value for seizures (PPV ≥ 0.90, see Methods; n = 7), and clinical ‘drop’ seizures that were reported by caregivers in daily diaries (Extended Data Fig. 4). Since participants with LGS experienced drop seizures on most days (median 61.5 of 91 sham days, range 20–91 in this cohort), we asked not whether a seizure occurred on a given day but whether seizure frequency was higher than usual. We therefore tested whether days with above-average seizure counts occurred at preferred phases of IEA cycles.

**Extended Data Figure 4:**
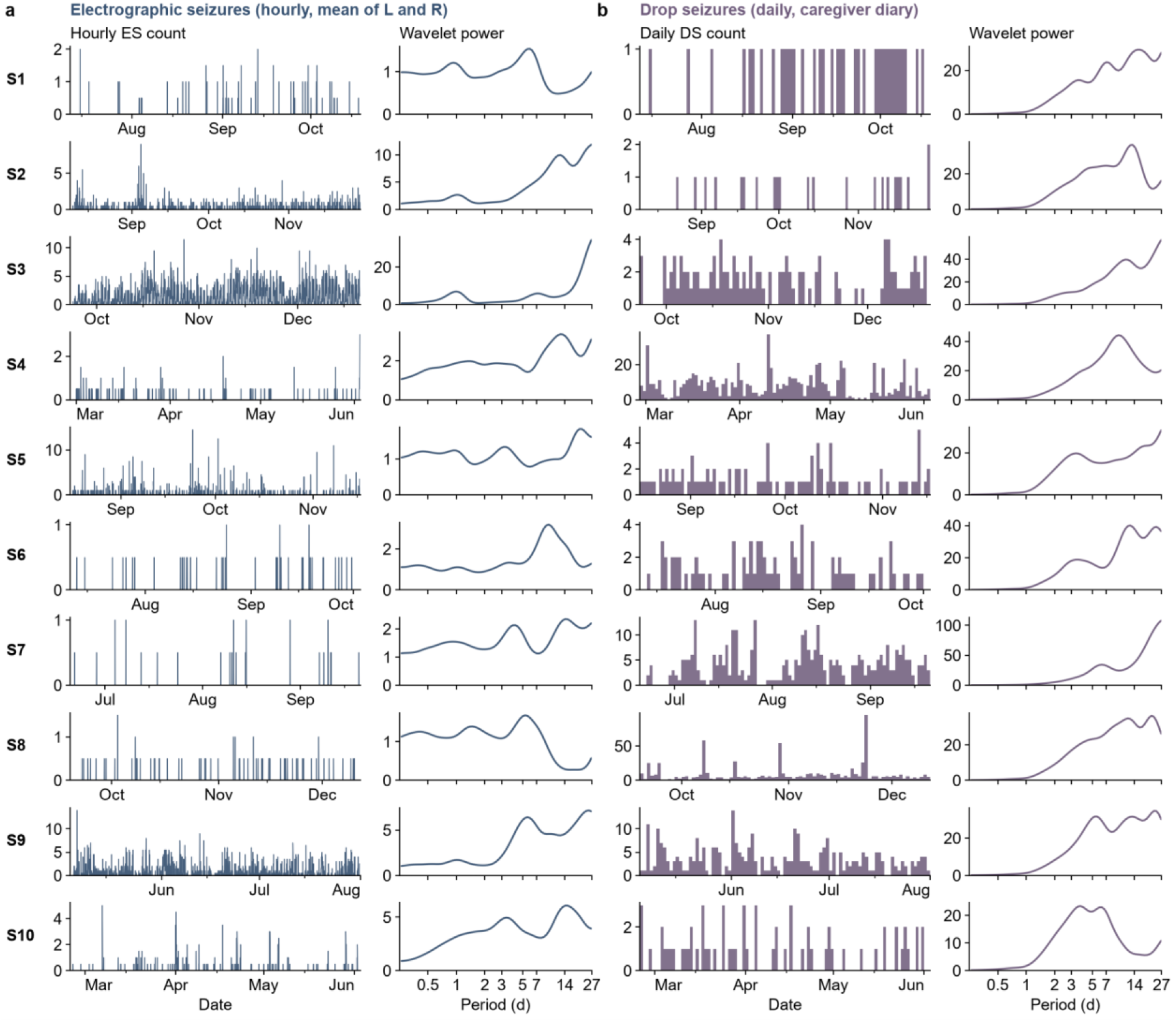
Electrographic and drop-seizure counts and their wavelet power spectra. **a**. Hourly electrographic seizure (ES; RNS long-episode) counts, averaged across the left and right devices, for each participant during the sham period (left), with the corresponding time-averaged wavelet power spectra (right). **b**. Daily drop-seizure (DS) counts from caregiver diaries (left), with the corresponding spectra (right). Days without a diary entry were counted as zero. ES spectra show circadian (∼1 day) peaks in several participants and multidien peaks in most. Diaries are recorded once per day, so DS spectra cannot resolve circadian rhythms and show multidien structure only. Spectra span periods of 0.25–27 days. S1–S10, participants; n = 10 participants, sham period.

We found that electrographic seizures, and days with above-average drop-seizure frequency, occur preferentially during the rising phase of the multidien IEA cycle in both cortex and thalamus, as shown in a representative participant (Fig. 3a), and across the cohort (Fig. 3b). Across the cohort, electrographic seizures were significantly entrained to the rising phase of the thalamic multidien IEA rhythm (R = 0.71, p = 0.024) but not the cortical rhythm (R = 0.50, p = 0.19). Similarly, clinical drop seizures were entrained to the rising phase of the cortical IEA rhythm (R = 0.54, p = 0.044) but non-significantly to thalamic IEA (R = 0.48, p = 0.095; Fig. 3b). Here, unlike previous work^18,39^, R (0–1) indicates how closely participants agreed on the preferred phase, with 1 meaning all participants had the same preferred phase. Risk-ratio maps across circadian and multidien phase^18^ showed that electrographic seizure risk was twice as high in the half of the thalamic multidien cycle around its peak as in the half around its trough (geometric-mean risk ratio 1.99, p = 0.031; Fig. 3c, Extended Data Fig. 5) but was not significantly modulated by the circadian rhythm alone or by cortical rhythms. Although strong circadian entrainment of seizures was present within individuals, the preferred phase varied more across individuals at circadian than at multidien timescales (Extended Data Fig. 6), consistent with historical and prior observations of circadian chronotype heterogeneity in focal epilepsy^3,35^.

**Figure 3:**
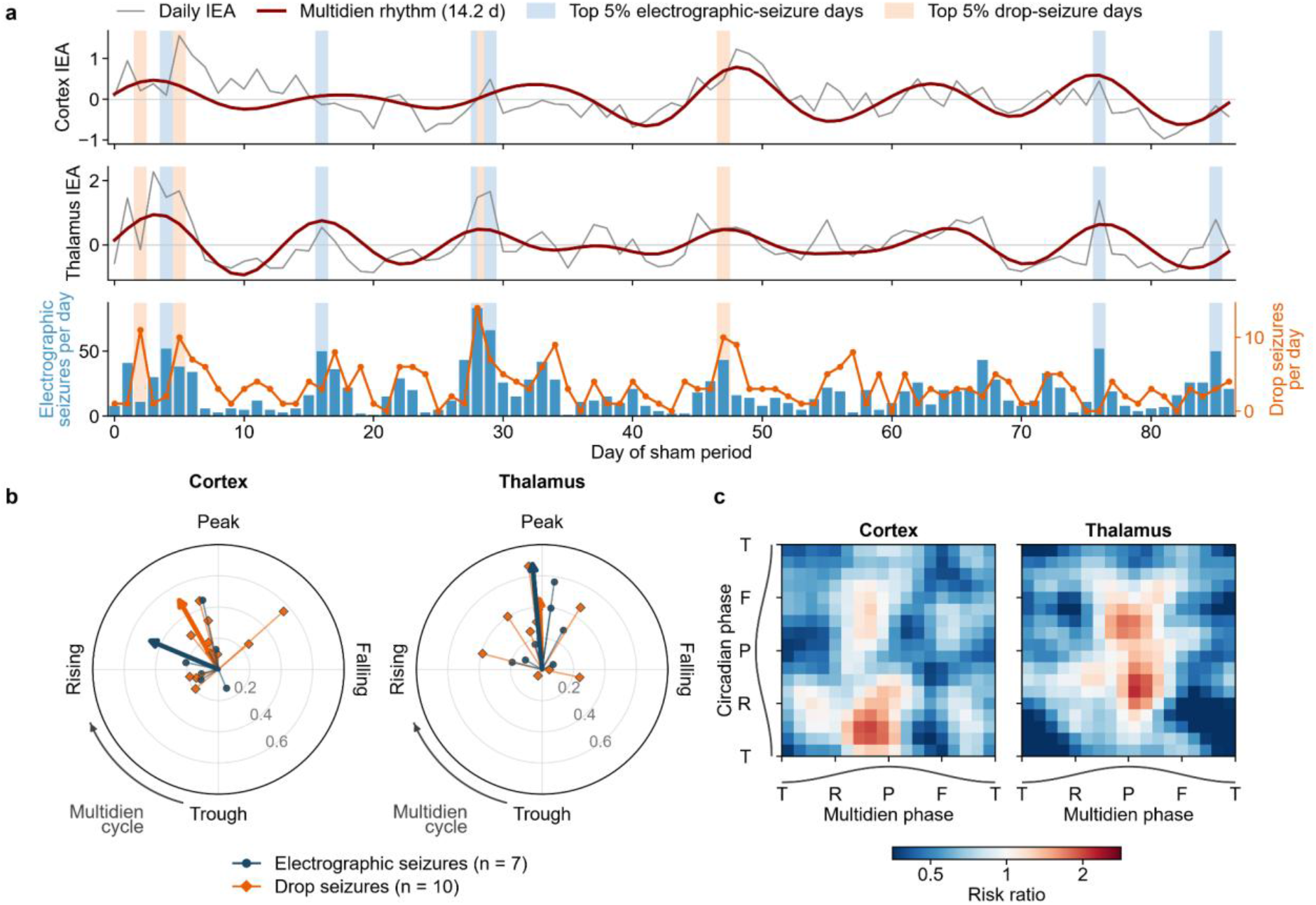
**Thalamocortical seizure cycles**. **a.** Representative participant (S9) over the sham period. Daily cortical (top) and thalamic (middle) IEA (grey: daily mean of z-scored hourly counts) overlaid with the thalamic dominant 14.2-day multidien rhythm (maroon). Bottom: daily electrographic seizures (total long episode count per day; blue bars) and drop seizures (orange trace). Shading marks days in the top 5% of electrographic (blue) or drop-seizure (orange) counts among days with seizures. **b.** Seizure phase relative to the broadband multidien IEA rhythm (1.5–27 d) in cortex and thalamus; curved arrow depicts the direction of one cycle. Thin lines show each participant’s preferred phase, with length = resultant vector length. Thick arrows show the cohort mean phase. Electrographic seizures (blue; n = 7, devices with PPV ≥ 0.90). Drop seizures (orange; n = 10, z-scored weighted by daily count). Electrographic seizures clustered at the thalamic multidien rising phase (R = 0.71, p = 0.024); cortex, R = 0.50, p = 0.19. Drop seizures clustered on the rising phase of the cortical rhythm (R = 0.54, p = 0.044); thalamus, R = 0.48, p = 0.095. Cohort tests used 5,000 sets of uniform random phases. **c.** Electrographic seizure risk ratio across circadian and multidien IEA phase (geometric mean, n = 7). Each bin’s seizure rate is divided by the rate in all other bins (18 × 18 bins of 20°, Gaussian smoothing, s.d. 20°). Waves along the axes show one cycle of each rhythm: T, trough; R, rising; P, peak; F, falling. Per-participant risk ratios are shown in Extended Data Fig. 5.

**Figure 4:**
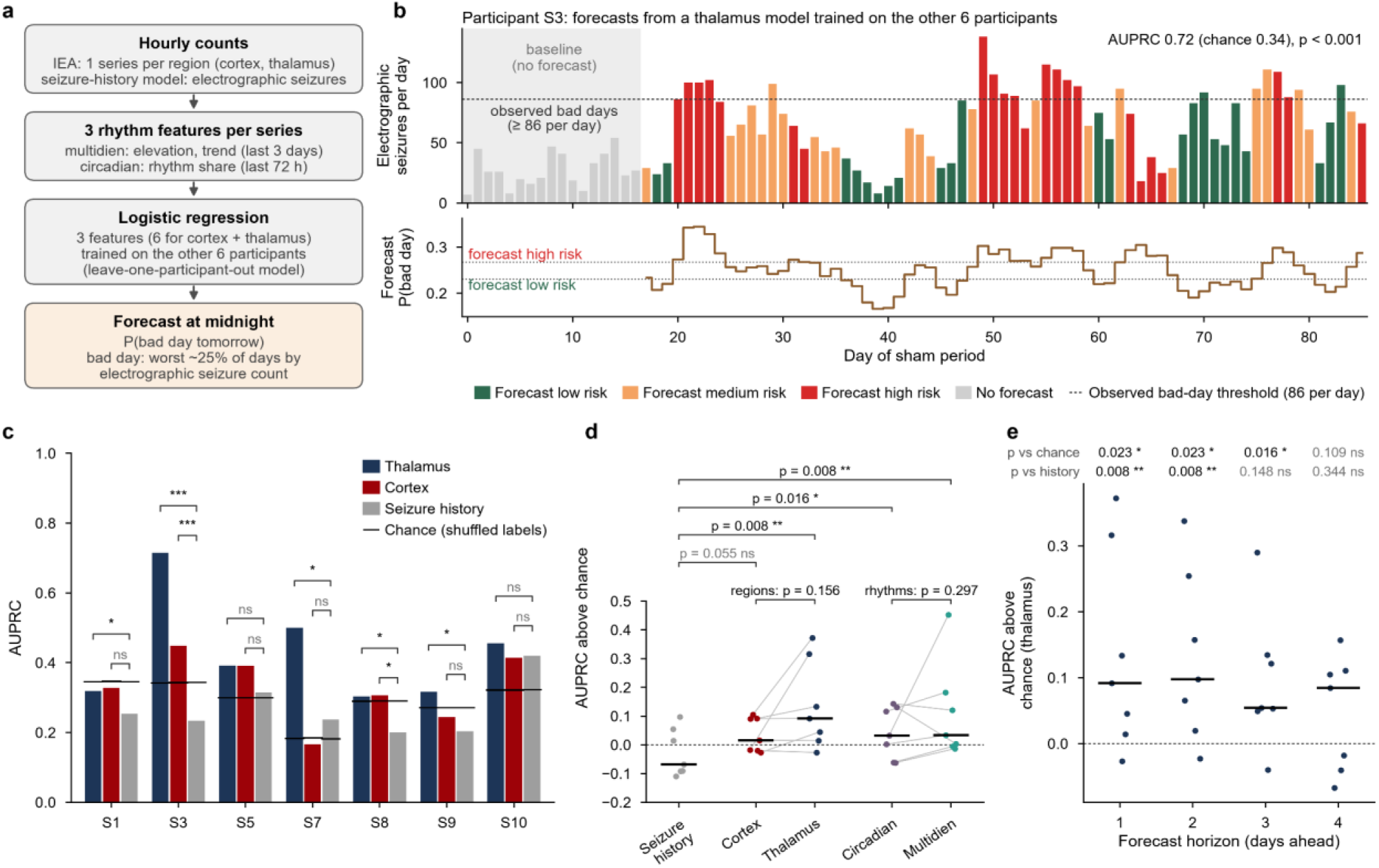
**Thalamocortical cycles forecast seizures**. **a.** Schematic overview of forecasting approach. Cortical and thalamic IEA were summarized as multidien elevation and trend (last 3 days) and circadian rhythm share (16–32 h Morlet band, last 72 h), relative to a 21-day baseline. Logistic regression trained on the other six participants (leave-one-participant-out) estimated each participant’s probability that the next day would be a bad day, defined as a day in that participant’s worst ∼25% of electrographic seizure (ES) counts. Features and bad-day thresholds were participant-specific, and only the model weights were learned from other participants. **b.** Representative participant (S3): daily electrographic seizure counts during SHAM, coloured by the thalamus model’s forecast risk (terciles of that participant’s forecast probabilities), with the forecast probability below (dotted lines: tercile cut-offs). The model was trained on the other six participants (leave-one-participant-out design); dashed line: observed bad-day threshold. AUPRC 0.72 versus 0.34 expected by chance (p < 0.001, 10,000 label shuffles). **c.** Per-participant AUPRC for forecasting more frequent electrographic seizures based on past seizures alone (seizure history model) versus thalamus or cortex models using cyclical information (multidien elevation, and trend; circadian share computed from past electrographic seizure counts (see methods); black lines: chance (10,000 label shuffles). Above chance (permutation test): thalamus 3/7, cortex 0/7, seizure history 0/7. Brackets: p-values of comparison against seizure history model (paired 7-day block bootstrap, one-sided). **d.** AUPRC above chance (dots: participants, lines: medians). Above chance: multidien 3/7, circadian 2/7. Brackets: p-values of comparison against seizure history model (one-sided Wilcoxon signed-rank); region and rhythm contrasts two-sided. **e.** Thalamus model by forecast horizon; one-sided Wilcoxon p values versus chance and seizure history. n=7 participants; *p<0.05, **p<0.01, ***p<0.001; ns, not significant.

**Extended Data Figure 5:**
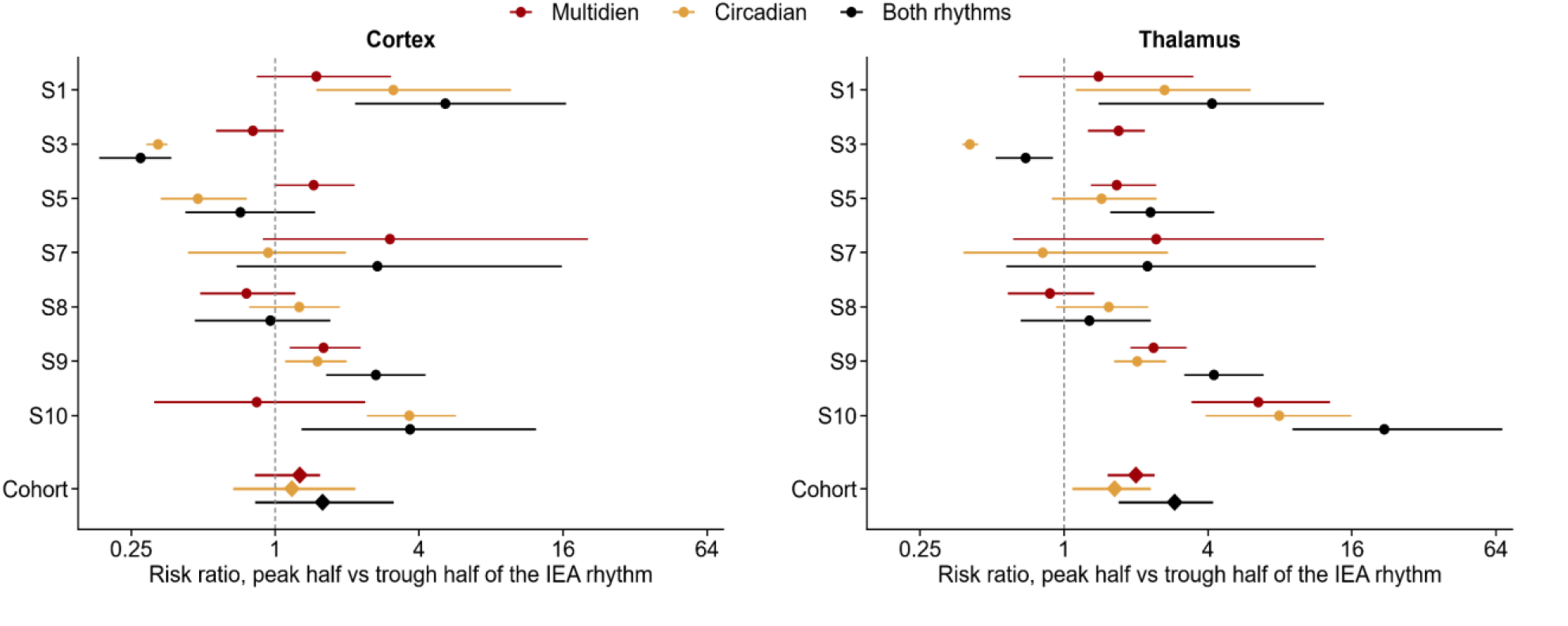
Electrographic seizure risk by IEA rhythm phase in each participant. Risk ratio of electrographic seizures (devices with PPV ≥ 0.90; n = 7) when the IEA rhythm was in the half of its cycle around the peak (within ±90° of the peak) versus the half around the trough, for the multidien rhythm, the circadian rhythm, and both rhythms together (both in the peak half vs both in the trough half). Dots: participants, with 95% CIs from 2,000 resamples of 7-day blocks. Diamonds: cohort geometric mean with interquartile range. In thalamus, seizure risk was higher in the peak half of the multidien rhythm (geometric-mean risk ratio 1.99, p = 0.031) and of both rhythms together (2.90, p = 0.047), but not of the circadian rhythm alone (1.63, p = 0.22). No cortical comparison was significant (multidien 1.27, p = 0.22; circadian 1.17, p = 0.58; both 1.58, p = 0.38). Two-sided Wilcoxon signed-rank tests on log risk ratios.

**Extended Data Figure 6:**
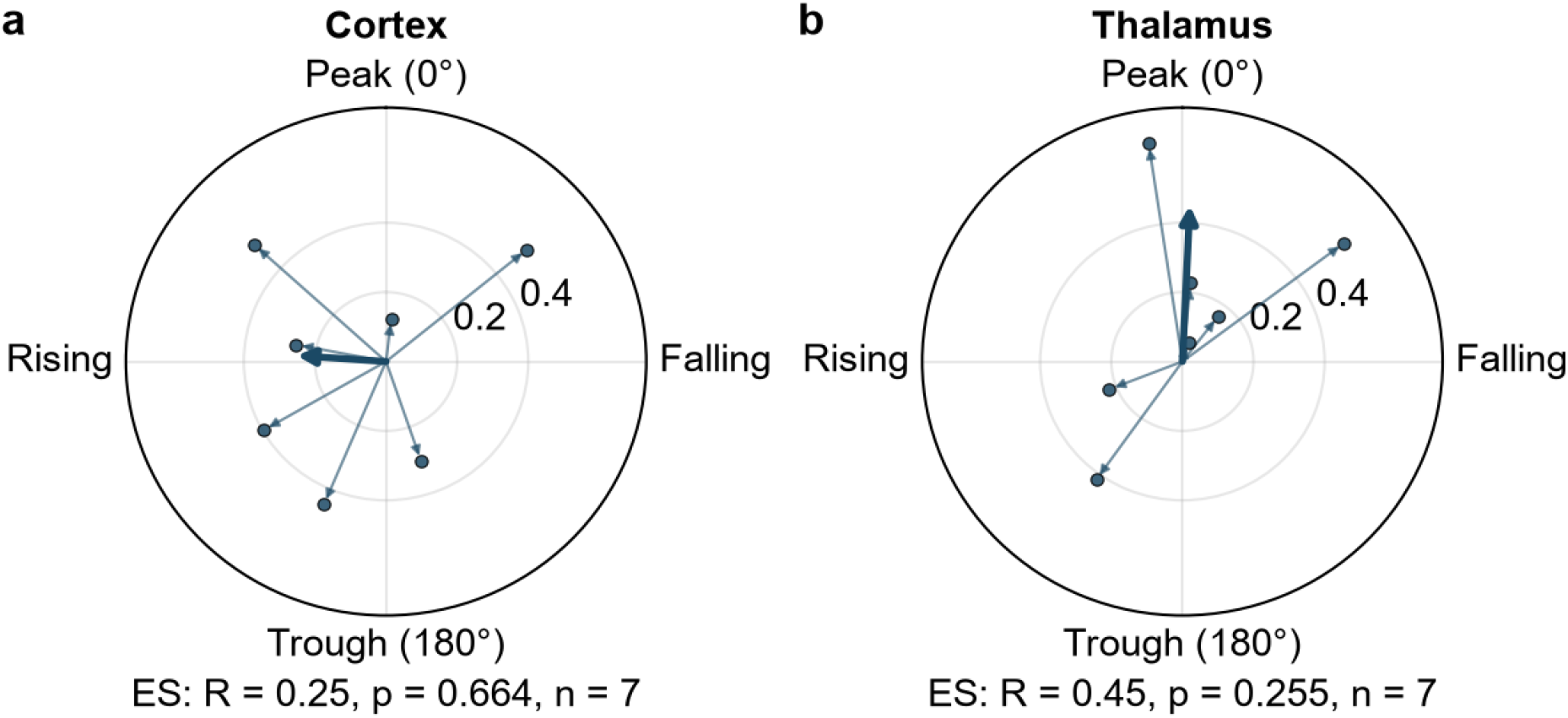
Circadian seizure phase-locking is not significant at the group level. Electrographic seizure phase preference relative to the circadian IEA rhythm (16–32 h) in cortex (a) and thalamus (b). Electrographic seizures were long episodes from devices with PPV ≥ 0.90, each long episode counted as one seizure. Thin arrows show individual participants (angle = preferred phase; length = mean resultant length R). The thick arrow is the cohort mean resultant vector. Phase 0° is the peak of the circadian rhythm and 180° the trough; the left and right halves are the rising and falling phases. Circadian phase preference was not significant in either cortex (R = 0.25, p = 0.66) or thalamus (R = 0.45, p = 0.25). This is consistent with prior observations in focal epilepsy that circadian phase-locking of seizures varies more across individuals than multidien phase-locking. Significance was assessed against 5,000 sets of uniformly distributed random phases. n = 7 participants, sham period.

Together, these findings reveal that, in LGS, seizure cycles are a network-level phenomenon involving thalamocortical interactions.

### Thalamocortical cycles can help forecast seizures

For people with epilepsy who experience near-daily seizures, forecasting 24-h seizure likelihood is otiose, but, for patients and caregivers alike, constant worry about days with worse-than-normal seizures can be disabling^42^. We therefore asked whether recent cortical and/or thalamic IEA rhythms indicate whether the coming day will have a higher rate of seizures than usual.

We tested this by building causal forecasting models that used previous days’ thalamic and cortical IEA activity to forecast whether the next day would be a ‘bad’ seizure day, defined as days with electrographic seizure counts falling in the participant’s worst ∼25% of days. We tested this in the seven participants who had at least one device yielding counts of long episodes that reliably tracked electrographic seizures (PPV ≥ 0.90). Daily electrographic seizure counts were positively correlated with diary-recorded drop seizures in these participants (median Spearman ρ = 0.22, range 0.04–0.70; positive in all seven, individually significant in four; two-sided Wilcoxon signed-rank p = 0.016), indicating that our forecasting target (electrographic seizures) tracks clinical seizure frequency.

We built a forecasting model where the inputs to the model were IEA from the preceding days, summarized as three features (each normalized to the participant’s own 21-day baseline): (1) multidien elevation (how far IEA over the last 3 days lay above or below baseline), (2) multidien trend (measure of whether IEA was rising or falling, by comparing last 3 days versus the 3 days before), and (3) the fraction of IEA variance explained by the circadian cycle over the last 72 h (Fig. 4a, Extended Data Fig. 7). Logistic regression models were trained on six participants and tested on the seventh (leave-one-participant-out design). Forecasts were causal because they were computed only using data recorded before the forecast day, and from a model trained on the other participants.

Since bad days made up only about a quarter of days, we evaluated the forecasting performance with the area under the precision-recall curve (AUPRC), which reflects how often the days flagged as highest risk by the model were bad days. The AUPRC of a random forecast is close to the fraction of bad days, rather than the 0.5 of receiver operating characteristic (AUROC) curves and was therefore favored as a performance metric. We estimated chance level for each participant by shuffling bad-day labels (median 0.30). This was slightly above 0.25 because bad days made up slightly more than a quarter of the days that were forecast. Thalamic models identified bad days above-chance across the cohort (median AUPRC 0.39 vs. 0.30 expected by chance; one-sided Wilcoxon signed-rank, p = 0.023). In the best-performing participant, AUPRC reached 0.72, more than double the 0.34 expected by chance (Fig. 4b). Thalamic forecasts were individually above chance in 3 of 7 participants (Fig. 4c). They also outperformed a baseline model using the same features computed from seizure history^43^ (median AUPRC 0.39 vs. 0.24; p = 0.008). The same conclusions held when using the area under the curve of sensitivity versus time in warning, a metric widely used in seizure forecasting^44,45^, and results were unchanged when bad days were defined as each participant’s worst 20% or 30% of days, with thalamic forecasts individually above chance in the same 3 of 7 participants throughout (Extended Data Table 2). Additionally, while thalamic and cortical models performed comparably (two-sided Wilcoxon, p = 0.156; Fig. 4d), cortical models did not exceed chance across the cohort (median 0.33, p = 0.234). Combining thalamic and cortical features did not improve performance compared to using thalamic features alone (median AUPRC 0.36 vs. 0.39; two-sided Wilcoxon, p = 0.81). Similarly, models using only the multidien features (elevation and trend) and models using only the circadian feature, each from both regions, performed comparably (median 0.34 vs. 0.30; p = 0.297). Thalamic forecasts remained above chance up to 3 days ahead (p = 0.023, 0.023 and 0.016 for 1–3 days) and outperformed seizure history up to 2 days ahead (p = 0.008 at both horizons; Fig. 4e).

These results suggest that thalamic epileptiform activity carries prospective information about seizure burden in LGS, forecasting unusually bad days better than recent seizure history.

### Baseline thalamic rhythm structure correlates with seizure reduction during stimulation

The ability to anticipate short-term fluctuations in disease severity using IEA cycles raised the question of whether cycles could prognosticate longer-term seizure reduction in response to therapeutic neurostimulation. Leveraging the clinical trial design, in which participants had a prospective pre-implant baseline period, successive blinded blocks of different stimulation paradigms (high-frequency stimulation, no stimulation (sham), and low-frequency stimulation), and then an open-label period, we asked how cycles measured in the absence of stimulation (sham) related to long-term clinical response to RNS therapy.

We first quantified the relative strength of multidien and circadian cycles during the sham period using the ratio of their peak amplitudes (Fig. 5a), as described previously^18^. We measured this ratio because it is relatively unaffected by differences in magnitude of each participant’s IEA rate and because it summarizes whether IEA fluctuations are dominated by daily modulation or by slower multidien fluctuations. Treatment response was measured by the change in drop-seizure rate from seizure diaries during the last 100 days of the open-label period relative to the prospective pre-implant baseline period. The end of the open-label period was chosen to allow for the maximum interval for the effect of RNS to develop, given previous work demonstrating RNS efficacy improves over time^46^. We found that participants with relatively weaker thalamic multidien rhythms or stronger circadian rhythms experienced greater seizure reduction during stimulation (Spearman ρ = +0.71, p = 0.022; Fig. 5b).

**Figure 5:**
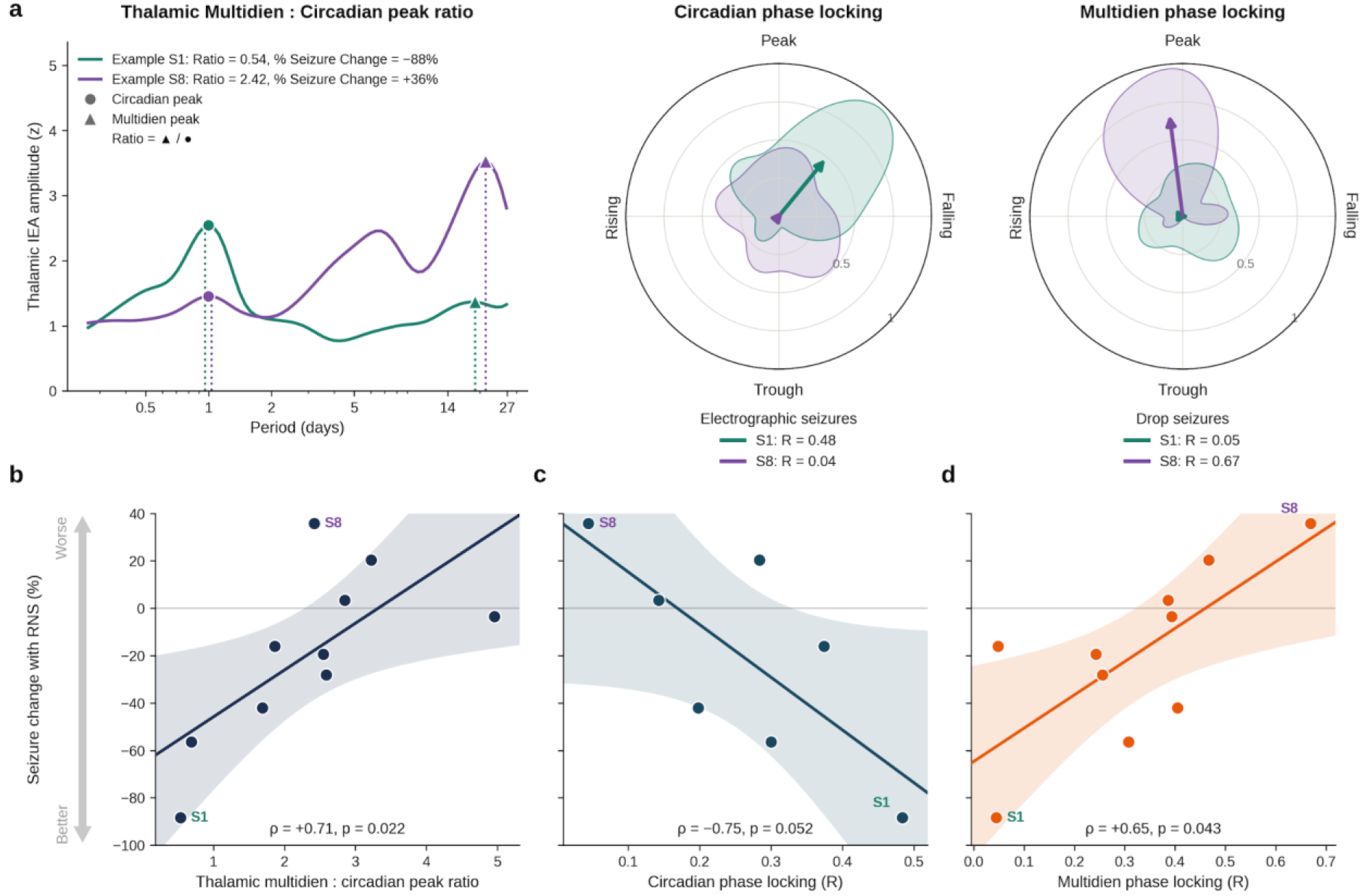
RNS efficacy correlates with baseline thalamic circadian and multidien rhythms. **a.** Two example participants with contrasting baseline rhythm structure. *Left:* thalamic IEA amplitude spectra during the sham period. Hourly counts were z-scored for each detector, the two detectors of each thalamic lead were summed, and left and right series were averaged before a Morlet wavelet transform (ω₀ = 3). Circles and triangles mark the circadian (16–32 h) and multidien (1.5–27 d) peaks, with dotted lines showing their positions. The peak ratio is the multidien peak amplitude divided by the circadian peak amplitude. S1 (green) has a prominent circadian peak and a weak multidien peak; S8 (purple) shows the reverse. *Middle and right:* phase of electrographic seizures on the circadian rhythm and of drop seizures on the multidien rhythm. Arrows show the preferred phase, and arrow length shows the strength of phase locking (resultant length R; outer circle = 1). Shading shows the smoothed distribution of seizure phases for each participant, drawn on a common scale separate from the R scale to highlight differences between the example participants. S1’s electrographic seizures are locked to the circadian rhythm (R = 0.48) and its drop seizures are not locked to the multidien rhythm (R = 0.05). S8 shows the reverse (R = 0.04 and 0.67). **b–d.** Percent change in drop-seizure rate (diary drop seizures per day) over the last 100 days of the open-label period relative to the prospective pre-implant baseline. Negative values indicate fewer seizures. The late open-label window allowed the most time for the effect of RNS to develop. Lines show least-squares fits with 95% confidence bands, for illustration; statistics are Spearman rank correlations. **b.** Baseline rhythm structure correlates with RNS efficacy. A lower thalamic multidien:circadian peak ratio (relatively stronger circadian rhythm) was associated with greater seizure reduction (n = 10; ρ = +0.71, p = 0.022). **c.** Circadian phase locking of electrographic seizures and RNS efficacy. Tighter locking of electrographic seizures to the thalamic circadian rhythm trended toward greater seizure reduction (n = 7; ρ = −0.75, p = 0.052). This analysis is limited to the seven participants with long-episode classifier PPV ≥ 0.9, as in Figs 3 and 4. Electrographic seizures were used because the diaries record daily counts without time of day, which is too coarse for circadian phase. **d.** RNS efficacy correlates with multidien phase locking of drop seizures. Tighter locking of drop seizures to the thalamic multidien rhythm was associated with less seizure reduction (n = 10; ρ = +0.65, p = 0.043).

**Extended Data Figure 7:**
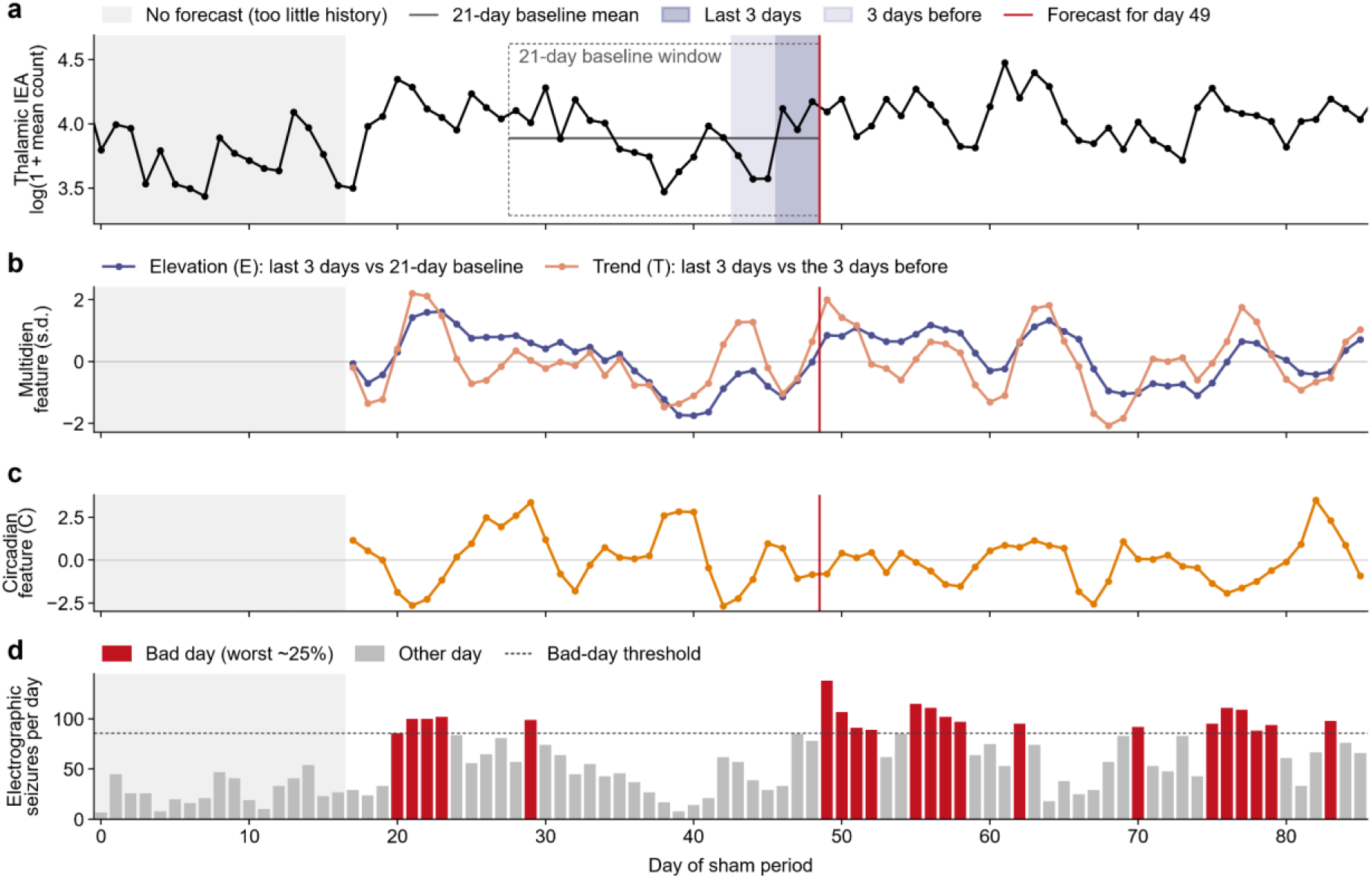
Construction of the forecasting features in one participant. Representative participant S3, thalamic model, sham period. **a**. Daily thalamic IEA (log(1 + daily mean of hourly counts)). The example forecast is issued at midnight before each day - here a representative day 49 is shown (red line), a bad day preceded by rising IEA, and uses only data recorded before it. Dotted box: the 21-day baseline window, grey line: 21-day baseline mean. Dark and light shading, the last 3 days and the 3 days before. **b**. Multidien features, each scaled by the baseline standard deviation (s.d.). Elevation (E) is the mean of the last 3 days minus the baseline mean. Trend (T) is the mean of the last 3 days minus the mean of the 3 days before. **c**. Circadian feature (C): the circadian fraction of IEA over the preceding 72 h minus its mean over the previous 21 midnights (Methods). **d**. Electrographic seizures per day. Red marks bad days, those at or above the participant’s threshold (dashed line): the count at which the share of sham days at or above it is closest to 25% (86 seizures per day for S3; 21 of 86 days). Grey shading (days 0–16), no forecast: E and T need at least 14 days of earlier data, and C needs at least 14 earlier midnights, so forecasting began on day 17. Each day’s E, T and C are the inputs that go into the logistic-regression model to give that day’s probability of a bad day (Fig. 4).

**Extended Data Table 2:** Robustness of bad-day forecasts to the performance metric and to the bad-day definition. Scores are reported as medians across the seven participants whose long-episode detection had a positive predictive value ≥ 0.90. Each participant’s bad days were defined as the ∼25%, 20% or 30% of days with the highest electrographic seizure count. Chance: for AUPRC, chance was defined as the mean score over 10,000 shuffles of the bad-day labels; for the time-in-warning AUC, chance was 0.5. Seizure history model: used the same three features computed from past electrographic seizure counts instead of from IEA. All p values are cohort-level: one-sided Wilcoxon signed-rank tests comparing the seven participants’ scores with chance or with the seizure-history model (n = 7 participants). AUPRC: area under the precision–recall curve; AUC: area under the curve.

| **Analysis** | **Model** | **Median score** | **Chance** | *p* **vs chance** | **Seizure history** | *p* **vs history** |
|---|---|---|---|---|---|---|
| AUPRC, worst ∼25% of days (main analysis) | Thalamus | 0.39 | 0.30 | 0.023 | 0.24 | 0.008 |
|  | Cortex | 0.33 | 0.30 | 0.234 | 0.24 | 0.055 |
| Time-in-warning AUC, worst ∼25% of days | Thalamus | 0.58 | 0.50 | 0.023 | 0.43 | 0.008 |
|  | Cortex | 0.58 | 0.50 | 0.078 | 0.43 | 0.188 |
| AUPRC, worst ∼20% of days | Thalamus | 0.34 | 0.28 | 0.016 | 0.20 | 0.008 |
|  | Cortex | 0.32 | 0.27 | 0.234 | 0.20 | 0.023 |
| AUPRC, worst ∼30% of days | Thalamus | 0.41 | 0.32 | 0.039 | 0.25 | 0.008 |
|  | Cortex | 0.32 | 0.32 | 0.188 | 0.25 | 0.039 |

We next examined whether the strength of seizure phase-locking to thalamic circadian or multidien cycles was also correlated with seizure reduction during stimulation. We found that stronger circadian phase-locking was correlated with improved outcomes (Spearman ρ = −0.75, p = 0.052; Fig. 5c), while multidien phase-locking had the inverse relationship (ρ = +0.65, p = 0.043; Fig. 5d). Together, these suggest that robust circadian rhythms may be a positive prognostic biomarker while strong multidien rhythms may be a negative prognostic biomarker for response to RNS therapy.

## Discussion

Seizure cycles are conserved across species, yet, in people, they have been characterized almost exclusively in focal epilepsy, using recordings made from the seizure-onset zone (SOZ)^9–11,17,35^. Here, using chronic ambulatory bilateral thalamocortical recordings from a clinical study of people with LGS, we show that circadian and multidien cycles also appear to organize epileptiform activity in a severe form of generalized epilepsy that involves thalamocortical networks. These cycles are synchronized across cortex and thalamus and between hemispheres, and interhemispheric synchrony is reduced in the setting of corpus callosotomy. As in focal epilepsy, seizure likelihood increases on the rising phases of multidien cycles^35^. Thalamic recordings forecast high-seizure days comparably to cortical data and outperform extrapolation of seizure history. Finally, baseline thalamic circadian and multidien IEA rhythms were differentially correlated with clinical response to RNS therapy. Together, these findings suggest that seizure cycles in LGS are a coordinated property of the thalamocortical network with potential to help forecast short-term fluctuation in disease severity and to prognosticate long-term response to neuromodulation.

Circadian and multidien seizure cycles are well established in focal epilepsy but remain poorly understood in generalized epilepsy and have not been characterized in LGS, a condition in which diverse etiologies converge on a shared thalamocortical network and clinical presentation^9,11,22,35,47,48^. Previously, cycles have almost exclusively been characterized in neocortical and hippocampal SOZs, and thalamic recordings have only shown day–night^32,33^ and multi-day^49^ variation in background activity but not cycles of epileptiform activity. We found that both circadian and multidien IEA cycles are present in cortex and thalamus in LGS, and that, as in focal epilepsy, seizures cluster on the rising phase of multidien IEA cycles^35^. This phase preference was consistent across individuals at multidien but not circadian timescales, again mirroring observations in focal epilepsy^11^. LGS often differs fundamentally from focal epilepsy in etiology, seizure types, electrographic features, and cognitive profile. That similar seizure cycles exist and share the same properties suggests that they reflect a general property of epileptic networks rather than of localized SOZ dynamics.

Multidien cycles were phase-synchronized within the thalamocortical network and across hemispheres, and interhemispheric synchrony was reduced in participants who had undergone corpus callosotomy. Proposed systemic drivers of seizure cycles, including hormonal, pharmacological, sleep-related, stress-related, and environmental factors, act on both hemispheres in parallel and would be expected to maintain interhemispheric synchrony regardless of callosal integrity^9^. Reduced synchrony in the setting of callosotomy suggests that alignment of multidien rhythms in distributed networks depends, at least partly, on direct interhemispheric connections. Given the small number of callosotomy participants, this interpretation warrants validation in larger, longitudinal cohorts, ideally with recordings of cycles made before and after callosotomy in the same individuals.

Thalamic rhythms forecast days with unusually high electrographic seizure counts comparably to cortical rhythms and outperformed seizure history, with models trained on other participants generalizing to new individuals. A purely speculative possibility is that thalamic multidien rhythms are shaped largely by cortical input. Cortex leads centromedian thalamic nucleus (CM) during generalized discharges in LGS, and callosotomy tended to reduce inter-thalamic synchrony in our cohort, despite sparse direct connections between the bilateral CM nuclei^36^. While this may appear counter-intuitive, this cortical drive may explain thalamic forecasting performance: CM integrates input from widespread cortical regions and may therefore carry a summary of network state that is incompletely represented by recordings from a single cortical region. However, our study was not designed to test these hypothetical possibilities, and confirmation will require further study. Thalamic neuromodulation is increasingly being considered in generalized and multifocal epilepsies, and, in these patients, the SOZ is diffuse, unknown, or distant from implanted electrodes^50–52^. If findings from our LGS cohort extend to other epilepsies, seizure forecasting need not depend on cortical sampling of a SOZ and could be implemented from the thalamic activity alone.

Baseline thalamic IEA rhythms correlated with long-term neuromodulation outcomes. Specifically, participants with relatively stronger circadian rhythms and weaker multidien rhythms had greater reduction in seizure frequency. As multidien rhythms may reflect a property of the underlying epileptic network, their magnitude may indicate a more pathologic network state, consistent with prior work suggesting that multidien IEA reflects overall epileptic state and response to anti-seizure medication^53^. Given prior observations that neuromodulation efficacy is tied to long-term changes in network dynamics, stronger multidien rhythms may reflect resistance to network modulation^54,55^. In line with our prior finding that efficacious medications modulate the strength of multidien cycles^53^, these findings suggest that multidien rhythms may also serve as a prognostic marker of neuromodulation efficacy. Prognostic biomarkers like this are needed because clinical outcomes remain highly variable across individuals and are poorly predicted by clinical features.

This study has limitations. The sample size is small and drawn from a single trial in a specific population with many participants excluded for technical reasons. Additionally, several analyses, including callosotomy comparisons (n = 3) and forecasting (n = 7), involve smaller subsets of participants. We restricted the cohort to participants with sufficiently long sham periods (approximately three months) to capture a few cycles at the longest multidien periods, but this limits the precision of rhythm estimates and the number of available participants. The open-label component of the trial was unblinded, and IEA detection settings were sometimes configured individually, although analysis was normalized within epochs of stable detection settings. The order of stimulation was randomized on either side of the sham period, but washout kinetics of neuromodulation are poorly characterized, and it remains possible that network effects residual from the first block would persist during the sham period and/or during the second stimulation block. Additionally, IEA measures determined from the sham period were without acute effects of stimulation but are not true baselines, as one stimulation block had already taken place. Drop attacks were recorded in diaries, a gold-standard clinical measure that is well-known to be imperfect^56^. Finally, cortical recordings came from frontal strips that were placed based on prior network analysis^27^. Our comparison is therefore between thalamus and therapeutically targeted cortex, not between thalamus and a cortical SOZ.

Seizure cycles are coordinated across bilateral thalamocortical networks and represent clinically relevant disease biomarkers in LGS. Cycle-informed approaches to neuromodulation therapy for diverse epilepsies may enable optimal patient selection, outcome prognostication, and seizure forecasting.

## Methods

### Study participants

Twenty participants with Lennox-Gastaut syndrome (LGS) were implanted with the NeuroPace RNS System as part of an ongoing clinical trial (NCT05339126). Of the 20 participants, we excluded one with a 12-day continuous gap in the sham recording, which exceeded our interpolation limit of 20% of the longest period analyzed (5.4 days for 27-day cycles); one with agenesis of the corpus callosum; five who had not completed the stimulation–sham–stimulation treatment block sequence; and three whose sham period was shorter than 80 days, the minimum needed to observe at least three cycles of the longest multidien rhythms analyzed. Ten participants were included. Each received bilateral frontal subdural strip and centromedian thalamic nucleus depth electrode coverage (Fig. 1a), providing chronic bilateral intracranial electroencephalography (iEEG) recordings from four sites: left and right cortex, and left and right thalamus. This study was approved by WCG IRB (protocol 20221633). All participants provided informed consent.

### Data acquisition

RNS devices store hourly counts of detector activity, which were used as a measure of interictal epileptiform activity (IEA). Clinical seizures (CS) were defined as the number of drop seizures recorded daily in caregiver diaries. Days without a diary entry (22 of 937 participant-days during the sham period, 2.3%) were counted as zero. The RNS device also records hourly counts of prolonged detection events (lasting longer than a pre-specified duration), known as long episodes. As described in prior work, long episode detection can function as a proxy for electrographic seizures (ES)^18^. For each separate recording epoch of a given device, a validated machine learning classifier^57^ (developed by NeuroPace) was applied to all available recordings of long episodes, which classified recordings as electrographic seizures (true positive) or interictal activity (false positive). Based on this classification, PPV was calculated as True Positive / (True Positive + False Positive). Long episode counts were used as a proxy for electrographic seizures only in devices with PPV ≥ 0.90 (i.e., only devices with PPV ≥ 0.90 were utilized in analyses of electrographic seizures).

### Preprocessing

Hourly count data from each detector was treated as a time series and missing hours were filled by kriging interpolation (linear variogram)^18^. All analyses used each device’s stimulation-free period (see ‘Rhythm structure and treatment response’ below). Since detection thresholds were programmed separately for each detector, the counts were z-scored across each detector over the analysis period (there were no changes to programming (stimulation or detection) during the analysis period). We then summed the two detectors of each lead to give one regional series (cortex or thalamus) per hemisphere. For phase preference analysis, left and right series were averaged.

### Extraction of circadian and multidien rhythms

We used a continuous complex Morlet wavelet transform to extract the amplitude and phase of each rhythm at every hour. We used a three-cycle wavelet (ω₀ = 3), and scales were spaced logarithmically (12 per octave) from 0.5 hour up to a period of 27 days. The maximum period was chosen based on data availability (such that there would be enough data to find at least three full cycles of each rhythm). The circadian band was defined as 16–32 h and the multidien band as 1.5–27 days. Since multidien rhythms are quasi-periodic, with periods that vary between and within individuals over time^58,59^, we used a broadband approach as opposed to a narrowband approach when quantifying multidien rhythms. We averaged the complex coefficients across each band to obtain a single broadband rhythm using an established broadband wavelet decomposition method^58,59^.

### Phase synchrony between regions

#### Synchronization index

Synchronization between regional IEA rhythms was measured using the synchronization index (SI), defined as the phase-locking value between two signals. For complex wavelet coefficients W₁ and W₂ of two regional series, the SI at scale s is defined as

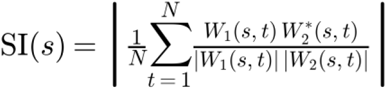

where * denotes complex conjugation and N is the number of hours. The SI ranges from 0 (no consistent phase relationship) to 1 (perfect phase locking). It was computed between left and right cortex, between left and right thalamus, and between ipsilateral cortex and thalamus (averaged over hemispheres for statistical comparisons and shown separately for each hemisphere in Fig. 2c,d). The observed SI was compared against a null distribution that was created using 100 surrogates per participant in which the hourly samples of the second series were randomly permuted in time. Surrogate spectra were averaged across participants, and the null is shown as the mean and 5^th^–95^th^ percentiles. For each participant, SI was averaged across scales within the circadian (16–32 h) and multidien (1.5–27 d) bands, and region pairs were compared with two-sided paired Wilcoxon signed-rank tests.

#### Phase difference

The phase difference between two regions within a band was obtained from the cross-product of their wavelet coefficients summed over the scales of the band. Its distribution over time was summarised by the circular mean μ and the resultant vector length R, defined as

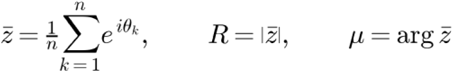

where θ*_k_* are the n hourly phase differences. R ranges from 0 (phase differences uniformly spread) to 1 (constant phase difference).

#### Corpus callosotomy

To test whether interhemispheric synchrony depends on direct cortico-cortical connections, we compared participants with (n = 3) and without (n = 7) a prior corpus callosotomy. For each participant, the interhemispheric multidien and circadian phase difference was summarised by its circular mean (angle) and band-averaged SI (length), and each group was summarised by the mean of these participant vectors. SI spectra were compared by permuting group labels, with the mean absolute difference between group-mean spectra over periods up to 27 days as the test statistic.

### Seizure phase preference

To test whether seizures occur preferentially at a particular phase of the multidien IEA rhythm, we assigned each seizure to the multidien phase at its time of occurrence. For electrographic seizures (ES), each long episode was assigned the phase of the hour in which it occurred. For clinical seizures (CS), which are recorded daily, the IEA series was first decimated to daily resolution (order-8 Chebyshev filter) and transformed with the same wavelet. Phase preference was quantified as the seizure-weighted mean resultant vector,

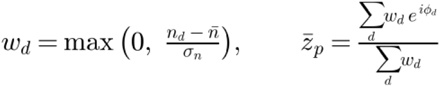

where φ_d_ is the multidien phase on day d, n_d_ is the number of drop seizures on that day, and n̄ and σ_n_ are the participant’s mean and standard deviation of daily counts. Weights are therefore zero on days with below-average seizures, and only above-average seizure days contribute. For ES, each long episode was weighted equally. The angle of z̄_p_ gives the participant’s preferred phase, and at least five events were required. At the cohort level, the mean resultant length of the participants’ preferred phases was compared with that of 5,000 sets of uniformly distributed random phases (p = fraction of the null at least as large as the observed value).

### Seizure risk ratio

Electrographic seizure risk across circadian and multidien phase was mapped as previously described^18^. For each participant, every recorded hour was placed on a grid according to its circadian phase (one axis) and multidien phase (other axis), divided into 20° steps (18 × 18 bins). For each bin, we counted the number of hours that fell in it and the number of long episodes that occurred during those hours. Both counts were smoothed across neighboring bins with a two-dimensional Gaussian kernel (s.d. 20°). The risk ratio of each bin was calculated by dividing its seizure rate (long episodes per hour) by the seizure rate in all other bins, and maps were averaged across participants as a geometric mean. We also computed the risk ratio when a rhythm was within ±90° of its peak relative to the remaining half of the cycle, for the multidien and circadian rhythms and for both together (both rhythms in their peak half vs both in their trough half), with the window centered on the rhythm peak. 95% confidence intervals were obtained by resampling 7-day blocks (2,000 resamples), and cohort log risk ratios were tested against zero with two-sided Wilcoxon signed-rank tests.

### Forecasting bad seizure days

#### Cohort and outcome

Forecasting was restricted to the seven participants with at least one device whose long episode detection had a positive predictive value (PPV) ≥ 0.90, so that long episodes were reliable seizure labels. Only data from devices with PPV ≥ 0.90 was included in this analysis, and bad seizure days were defined as the worst ∼25% of days with highest long episode count for each participant. As a sensitivity analysis, the full analysis was repeated with bad days defined as the worst ∼20% and ∼30% of days.

#### Features

Forecasts were calculated at midnight before each day D using only data recorded before D. In the seven participants included in forecasting, the stimulation-free recording lasted 82–97 days. Each forecast was issued at midnight and used only data recorded before the forecast day. Each feature was compared with a baseline: the preceding 21 days, or all available days if fewer (minimum 14). Since the circadian feature also requires 3 days of baseline data, the first forecast was made on day 18. The data available to a forecast therefore ranged from 17 days (first forecast) to 81–96 days (last forecast). Resolving a rhythm by wavelet transform requires about three cycles. With 17 days, only periods up to about 6 days can be resolved, whereas the longest multidien period in this study (27 days) requires 81 days. Multidien features for the forecasting analysis alone were therefore computed from trailing moving averages of the daily series (instead of from wavelet convolution), which are available from the first forecast. The moving average of the daily series was defined as y_d_ = log(1 + x̄_d_), where x̄_d_ is the mean hourly IEA count of a lead on day d. Multidien elevation E and trend T were defined as

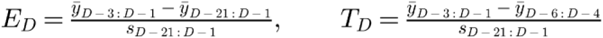

where ȳ_a:b_ is the mean of y over days a to b and s_D−21:D−1_ is its standard deviation over the preceding 21 days. The multidien elevation feature (E) indicates where the participant is in the multidien cycle relative to their recent baseline, and the multidien trend feature (T) indicates whether IEA is rising or falling. The circadian feature was defined as the circadian rhythm’s share of IEA variance over the preceding 72 h,

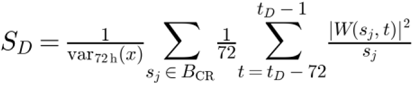

where W(s_j_, t) are the wavelet coefficients at scales s_j_ within the circadian band B_CR_ (16–32 h), t_D_ is midnight before day D, and var₇₂ₕ(x) is the variance of the hourly series over the same window. The circadian feature C_D_ was calculated as the difference between S_D_ and its mean value over the preceding 21 midnights. A seizure-history model (used for comparison) used the same three features computed from the hourly electrographic seizure counts.

### Models

Bad days were forecast with L2-penalized logistic regression,

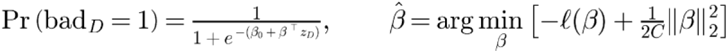

where z_D_ is the vector of standardized features for day D, ℓ(β) is the log-likelihood and C sets the strength of the penalty. Models were evaluated by leave-one-participant-out cross-validation, with C ∈ {0.001, 0.01, 0.1, 1} chosen by an inner leave-one-participant-out loop that minimized log loss. Separate models used thalamic features, cortical features, or both; two further models used only the circadian or only the multidien features of both regions.

### Evaluation

Performance was the area under the precision–recall curve (AUPRC), which is suited to the minority class of bad days. For comparability with prior forecasting studies, we also computed the area under the curve of sensitivity (fraction of bad days flagged as high risk) versus time in warning (fraction of all days flagged as high risk) across warning thresholds^44,45^. Significance against chance was calculated by permuting bad-day labels (10,000 permutations), while significance against a baseline model based on seizure history was calculated by a paired bootstrap of 7-day blocks (10,000 resamples). At the cohort level, model performance (AUPRC) was compared with chance and with seizure history baseline model by one-sided Wilcoxon signed-rank tests. Model performance between thalamic and cortical models, and between multidien and circadian models was evaluated using two-sided tests. Model performance at multiple forecast horizons was evaluated to assess how far ahead IEA rhythms carry information. This was performed by training models with the target shifted to day D + h − 1 for horizons h = 1–4 days, using the same features. Thus h = 1 predicts the day beginning at the forecast time and h = 4 the day starting 72 h later. All tests were repeated at each horizon.

### Rhythm structure and treatment response

#### Trial protocol

Participants underwent a prospective pre-implantation period where baseline seizure frequency was recorded through daily seizure diaries. After device implantation and a recovery period, a single-blind three-arm protocol was pursued in which the devices delivered high-frequency stimulation (HFS; 100 Hz) in one period and low-frequency stimulation (LFS; 5 Hz) in another. In a third, sham period, the devices recorded but did not stimulate. The blinded protocol was followed by a 12-month open-label period of stimulation. The sham period lasted 83–112 days and was the analysis period for all rhythm and seizure analyses. Because detection settings can change at programming visits, the sham period ended at the programming visit that began the next stimulation period, which shortened it by less than one day.

#### Efficacy

Efficacy was the percent change in drop-seizure rate (diary-recorded drop seizures per day with a diary entry) over the last 100 days of the open-label period, relative to the prospective pre-implant baseline. The prospective baseline was the diary kept from the initial clinic visit to the day before implant. The late open-label window was chosen to allow the longest time for the effect of RNS to develop. Negative values indicate seizure reduction.

#### Peak ratio

To summarise each participant’s rhythm structure without stimulation, we computed the ratio of multidien to circadian peak amplitude in the thalamus during the sham period, adapted from prior work.¹¹ Thalamic IEA series were constructed as described in Preprocessing: the low and high frequency detectors were z-scored and summed, and left and right series were averaged. Three thalamic high frequency detectors recorded detections in fewer than 1% of sham hours, thus for those leads, the low frequency detector alone was used for peak amplitude ratio calculation. Series were transformed with the Morlet wavelet described in Extraction of circadian and multidien rhythms. The amplitude spectrum was the square root of the wavelet power averaged over the sham period. The peak amplitude in each band (circadian, 16–32 h; multidien, 1.5–27 d) was the highest local maximum of the amplitude spectrum within that band, or the band maximum if no local maximum was present. The peak ratio was the multidien peak amplitude divided by the circadian peak amplitude.

#### Seizure phase preference and efficacy

We tested whether the strength of seizure phase preference was associated with efficacy. Strength was measured as the resultant length R from Seizure phase preference, computed in the thalamus. For electrographic seizures, the same procedure was applied to the circadian rhythm, with each long episode assigned the circadian phase of the hour in which it occurred. This analysis was restricted to the seven participants with PPV ≥ 0.90 for electrographic seizures. For drop seizures, R was computed on the multidien rhythm (n = 10).

### Statistics

Comparisons of IEA forecasts with chance and with seizure history were performed with one-sided tests, and two-sided tests were used for other comparisons. Associations with efficacy were tested with Spearman rank correlation. Lines and shaded regions show least-squares fits with 95% confidence intervals and are for display only. Permutation p-values were computed as (1 + number of null values at least as extreme as the observed value)/(1 + number of permutations), and random seeds were fixed. n refers to participants throughout. Analyses used Python 3.11 (NumPy 1.26.4, SciPy 1.16.3, pandas 2.3.3, statsmodels 0.14.5, pycwt 0.5.0b0, PyKrige 1.7.3); forecasting used Python 3.14 (scikit-learn 1.9.0).

## Data Availability

The data analyzed in this study is subject to the following licenses/restrictions: Data in this publication may be made available to researchers for academic use. Requests sent to will be reviewed in accordance with NeuroPace data sharing policy.

## Acknowledgements

We thank the epileptologists and NeuroPace field engineers at all study sites for data collection. RNS System: CAUTION - Investigational device. Limited by US law to investigational use for LGS.

## Contributions

N.P.S., A.C.G., M.L., V.R.R., A.N.K., and M.O.B. conceived and designed the study. M.F.A., L.J., and M.J.M. facilitated data collection and provided feedback on computational methods. N.P.S., A.C.G., and M.L. conducted the analyses, supervised by V.R.R. and A.N.K. V.R.R., A.N.K., M.O.B., E.F.C. and J.D.R. provided feedback on the analyses and manuscript. All authors reviewed and approved the final submitted version.

## Ethics declarations

### Ethics approval

This study was approved by WCG IRB (protocol 20221633). All participants provided informed consent.

